# PANDAWAN Adventure: A virtual reality serious game to reduce procedural anxiety and in-scanner head motion in children undergoing MRI

**DOI:** 10.64898/2026.12.22.26371087

**Authors:** Carole Guedj, Ana-Mateea Cerchez, Bruno Bonet, Christina Zavlanou, Christophe Mermoud, Solange Denervaud, Damien Marie, Clara James, Emmanuel Badier, Frédéric Grouiller

## Abstract

MRI is often a source of anxiety for children and discomfort can lead to head motion that degrades image quality, requires repeated acquisitions and/or leads to sedation. Virtual reality (VR) preparation is increasingly proposed as a low-cost alternative to mock-scanner training, but most studies have assessed self-reported anxiety in simulated settings, with mitigated results. Whether VR preparation reduces head motion during a real MRI examination, beyond conventional preparation, remains under explored.

We developed PANDAWAN Adventure, a VR serious game that reproduces the scanner environment and guides children, with a companion character, through each step of the examination. It ends with eye-tracking-based stillness training with real-time feedback. We retrospectively compared in-scanner head motion in 263 children aged 4.6–18 years who had received one of three preparation protocols before a resting-state fMRI scan: oral explanations only (n = 53), oral explanations and a mock-scanner session (n = 72), or oral explanations, a mock-scanner session and PANDAWAN Adventure (n = 138). Head motion was quantified as mean and maximum framewise displacement (FD) and compared between the three groups. Children who completed PANDAWAN Adventure moved significantly less than those who received explanations only and those who also had mock-scanner training. Maximum FD showed the same pattern.

These results showed that adding a brief VR preparation to oral explanations and mock-scanner training was associated with markedly lower head motion during a real MRI examination. This further suggests a decrease in anxiety among children, which will need to be confirmed in a randomized trial that includes direct measures of anxiety. VR serious games appear to be a promising, low-cost and non-pharmacological way to help children better cope with MRI scans, both in clinical settings and in research contexts.

## 1. Introduction

Magnetic Resonance Imaging (MRI) is a valuable imaging technique, but its enclosed space and the loud noise may create an uncomfortable environment for the patient. The procedure is especially distressing for children: between 40% and 60% of children experience elevated anxiety before a new medical procedure such as an MRI (Kain et al. 1996; Ahmed et al. 2011), which makes preparing children for this examination a priority.

Heightened levels of anxiety and discomfort during MRI scanning in children can result in movement during the scan, which may jeopardize image quality. Even modest motion has measurable consequences: in a clinical paediatric sample, 14.3% of children with a mean displacement above 0.5 mm had non-diagnostic images (Afacan et al. 2016). Such images require repeated acquisitions or examinations, which lengthen scanning time, consume healthcare resources and may delay diagnosis. The problem is not limited to clinical settings: in developmental neuroimaging research, more than 40% of children aged 7–9 years failed at least one fMRI run (Yerys et al. 2009), at a substantial cost in time and resources. Whether anxiety translates into head motion is, however, debated. Klaming et al. (2015) found no relation between anticipatory anxiety and movement during scanning. However, their participants were adults, and motion was estimated differently, using tracker scans acquired only every 2 to 8 minutes, which may have failed to capture smaller movements. They also suggest that anxiety may have produced a freezing response rather than movement. How anxiety is measured also matters, as shown by Dantendorfer et al. (1997). Although they did not find a relationship between general anxiety and in-scan motion in adults, patients who reported being anxious about the technical apparatus had significantly more motion artifacts.

This aspect of anxiety might be particularly relevant for children, who may focus more on the setting around them than on the medical outcome of the examination. In more than 1000 children aged 6-10 years, Eijlers et al. (2023) found that higher MRI-related state anxiety, reported by both the child and the researcher, was associated with poorer image quality, assessed with a motion-based measure. Children with more emotional and behavioral difficulties directed were also more anxious about the MRI and less likely to take part in the actual scan. Thus, although evidence in adults is mixed, the relationship between anxiety and image quality has been shown in children. We therefore consider in-scanner head motion a relevant behavioral index of scan tolerance, associated with, but not equivalent to, anxiety.

In clinical settings, young children are often sedated or anesthetized to obtain motion-free scans. Sedation can be effective but is not without risk (Artunduaga et al. 2021), and it adds costs and logistical burden. Non-pharmacological interventions can be implemented at different stages of the MRI examination, including preparatory materials before the scan, visual and auditory distraction during acquisition, and reward-based strategies to encourage cooperation. A recent meta-analysis found that such interventions can reduce the need for sedation and general anaesthesia in paediatric MRI (Thestrup et al. 2023). Given that anticipatory distress can develop well before a medical procedure, interventions targeting the preparatory phase are particularly relevant. Preparatory interventions for paediatric radiological procedures include educational materials, videos, familiarization activities, and mock-scanner training, aiming to reduce anxiety and improve children’s understanding of and cooperation with the examination (Bray et al. 2022; Thestrup et al. 2023). In paediatric MRI specifically, a meta-analysis found that children who underwent preparatory interventions were nearly twice as likely to complete an examination without sedation or general anaesthesia (Suzuki et al. 2023).

Mock scanners are an established non-pharmacological preparation method. Children who train in a mock scanner tolerate the noise and confined space better and require anesthesia less often during the actual scan (Carter et al., 2010). In research settings, even a brief mock-scanner session reduces head motion during real scanning (Gao et al. 2023), and combined with in-scan strategies, mock-scanner training allows low-motion data to be acquired in children during long protocols (Horien et al. 2020). However, mock scanners are costly and require dedicated space and trained staff, which limits their availability outside large centers. More accessible alternatives have therefore been explored. In a multi-site study of 222 children aged 4–10 years, Barnea-Goraly et al. (2014) obtained high-quality T1-weighted scans in 92% of children after a first session, whether children had trained with a commercial simulator or with an inexpensive set-up combining a toy tunnel, a vibrating mat and a video player. Nevertheless, the results were based on categorical assessments of image-quality rather than on a quantitative, continuous measure of head motion.

Virtual reality (VR) offers a way to combine the low cost and portability of such simple approaches with a realistic and standardized rendering of the examination: the scanner room, the scanner’s sounds and each successive step of the procedure. Unlike a mock scanner, VR preparation can be repeated and include interactive elements, such as games that train children to stay still with immediate feedback. More broadly, VR is an established medium for exposure to feared situations. VR exposure therapy reduces anxiety, with effects comparable to in vivo exposure (Carl et al. 2019; Powers and Emmelkamp 2008), and VR exposure has been used successfully to prepare children for other medical procedures, such as day-care surgery (Eijlers et al. 2019). VR preparation for MRI has therefore received growing attention, but its evaluation remains limited. Stunden et al. (2021) compared three preparation methods in a randomized trial of 84 children aged 4-13 years: a child-friendly booklet, a Child Life Program with the hospital’s MRI simulator, and a VR app including a stillness game. The groups did not differ in success during a simulated scan or in children’s anxiety. More recently, in a randomized trial involving 96 children aged 7-17 scheduled to have an MRI, a preparatory VR game was well accepted but did not reduce procedural anxiety, fear or physiological stress compared with standard care (Gardner et al. 2026). A recent meta-analysis likewise found no significant reduction in pre-MRI anxiety after VR preparation, while noting that the available evidence was limited and heterogeneous (Saliba et al. 2025). Evidence on head motion is scarcer still. In a small within-subject study of 11 adolescents, a gamified VR simulation with real-time stillness feedback produced less head motion than passive VR or video, but motion was measured in the simulation rather than in a scanner (Yang et al. 2025). Other trials are ongoing, with the percentage of needed sedation rather than motion as the primary outcome (Erdős et al. 2025). Importantly, most VR preparation studies relied mainly on questionnaires (e.g. Ashmore et al. 2019; Nakarada-Kordic et al. 2020), and outcomes were rarely measured during a real MRI examination.

Emotional processing theory may explain why VR preparation could reduce fear. According to Foa and Kozak (1986), fear includes a tendency to escape the threat, which in the MRI setting shows when children move or ask to stop the scan. Fear decreases when we face the feared situation while receiving new, reassuring information. Current models refer to this phenomenon as ‘inhibitory learning’: a new, reassuring experience does not erase the initial fear but competes with it (Craske et al. 2014). VR preparation can provide such an experience, presenting the scanner and each step of the examination in a friendly, gamified and controllable context.

Previous studies have mostly evaluated VR preparation in simulated settings, relied on subjective outcomes, and compared VR with other methods rather than testing it as an addition to them. It therefore remains unclear whether VR provides a benefit beyond conventional preparation and mock-scanner training on an objective measure of scan tolerance. In this study, we addressed these gaps by investigating whether adding PANDAWAN Adventure, a VR preparatory game we developed, to oral explanations and mock-scanner training reduced head motion during a real MRI examination in children. We compared three groups: children who received oral explanations only; oral explanations and a mock-scanner session; or oral explanations, a mock-scanner session, and PANDAWAN Adventure. Head motion, quantified as mean framewise displacement (FD), was used as a quantitative, behavioral index of scan tolerance. We hypothesized that children who also completed PANDAWAN Adventure would show the lowest head motion.

## 2. Methods

The study combined head-motion data from three previously conducted studies, corresponding to the three preparation conditions described above (oral explanations only; oral explanations and mock scanner; oral explanations, mock scanner and PANDAWAN Adventure). The study including PANDAWAN Adventure was approved by the Cantonal Commission for Ethics in Human Research of Geneva (CCER) and registered at ClinicalTrials.gov (NCT05912270). The studies including children prepared with oral explanations only or with oral explanations and a mock scanner were approved by the Cantonal Commission for Ethics in Human Research of Vaud (Commission cantonale d’éthique de la recherche sur l’être humain, CER-VD; project no. 2018-00244). All procedures were conducted in accordance with the Declaration of Helsinki. Written informed consent was obtained from the parents or legal guardians of all participants, and all children gave written or oral assent before participation.

### 2.1 Population

Data from a total of 263 children and adolescents, aged from 5 to 18 years old (147 girls), was included in this analysis. Inclusion criteria were no history of psychiatric or neurological disorders and no MRI incompatibility. Group characteristics are presented in Table 1 (see Result section).

**Table 1.** Characteristics of the three preparation groups (N = 263).

| **Preparation group** | **n** | **Age, years mean (SD)** | **Age range, years** | **Girls / boys** | **Mean FD (SD)** | **Median of Mean FD** | **Max FD (SD)** | **Median of Max FD** |
|---|---|---|---|---|---|---|---|---|
| Explanations | 53 | 9.25 (2.17) | 5.4–14.6 | 27 / 26 | 0.56 (0.68) | 0.32 | 7.72 (7.99) | 3.85 |
| Explanations + mock scanner | 72 | 10.83 (2.94) | 4.6–18.0 | 42 / 30 | 0.33 (0.44) | 0.20 | 6.49 (13.39) | 2.51 |
| Explanations + mock scanner + PANDAWAN Adventure | 138 | 7.20 (0.82) | 5.5–9.0 | 78 / 60 | 0.21 (0.15) | 0.17 | 3.70 (5.12) | 1.63 |
| **Total** | **263** | **8.61 (2.47)** | **4.6–18.0** | **147 / 116** | **0.31 (0.42)** | **0.18** | **5.27 (8.83)** | **2.11** |

FD values are unadjusted arithmetic means and medians; age- and sex-adjusted geometric means are reported in the text; FD = framewise displacement in mm; SD = standard deviation.

### 2.2 General procedure

Data was collected at two centers. Children in groups 1 and 2 were recruited in Lausanne and were scanned at the Lausanne University Hospital after preparation with oral explanations only, or with oral explanations and a mock-scanner session. Children in group 3 were recruited in Geneva and were scanned at the Brain and Behaviour Laboratory (BBL) of the University of Geneva after preparation with oral explanations, a mock-scanner session and PANDAWAN Adventure. The three groups therefore received preparation of increasing intensity and immersion, as described below. Head-motion data from previously conducted studies were retrospectively combined for the present analysis

#### 2.2.1 Group 1: Oral explanations

Children in group 1 (n = 53; aged 5.4-14.6 years; girls = 27) received short, playful explanations about the MRI procedure, lasting about 5 to 10 minutes. To introduce a more practical aspect to this procedure, we used a small self-made model of the MRI room. A doll was placed in a tube mimicking the scanner, thus illustrating the situation the children will experience during the scan. We also introduced the children to “the three secrets of the MRI scanner”: the scanner makes strange noises, metallic objects are not allowed inside the scanner and remaining still is important.

#### 2.2.2 Group 2: Oral explanations and mock scanner

Children in group 2 (n = 72; aged 4.6-18 years ; girls = 42) attended the same presentation as the group 1 and had access to a mock scanner. They were then invited to lie down inside it, listen to the sounds produced by the scanner, wear the mock head coil, and practice staying still. Afterwards, they watched a video of themselves in the mock scanner. This training took about 20 minutes in total. Children who did not want to enter the mock scanner instead used a doll: they played the role of the operator and pretended to scan the puppet, while receiving the same information.

#### 2.2.3 Group 3: Oral explanations, mock scanner and PANDAWAN Adventure

Children in group 3 (n = 138; aged 5.5-9 years; girls = 78) received all three types of preparation across two visits. At the first visit, at least three days before the scan, they attended an explanatory briefing supported by slides explaining the “three secrets of MRI scanner” (see above) and a video clip of a child participating in the same MRI study. They then took part in a mock-scanner session, in which they became familiar with the MRI environment, the scanner sounds and the study procedures. On the day of scanning, children completed a VR-based MRI training session with PANDAWAN Adventure (see below Section 2.3), just before undergoing the MRI scan.

### 2.3 PANDAWAN Adventure

#### 2.3.1 Design

PANDAWAN Adventure is a VR serious game developed for French-speaking children aged 6 to 12 years. It has three objectives: (1) to teach children the safety rules around the scanner, (2) to reduce fear by exposing them, step by step, to the conditions that make MRI stressful, and (3) to train them to keep their head still during the scan (MRI simulation). Its design followed the Serious Game Design Assessment framework (Mitgutsch and Alvarado 2012), and the scenarios were developed with a radiographer with 16 years of experience in medical imaging.

#### 2.3.2 Technical implementation

The game runs on a Pico Neo 3 Pro Eye headset (ByteDance, Beijing, China), which is equipped with built-in eye tracking and head tracking systems. The game was developed in Unity (version 2019.4.16) using development frameworks that support navigation, object manipulation and user interface interactions in the virtual environment (Unity XR Platform Software Development Kit (SDK), XR Interaction Toolkit). Scripts were written in C#, and animations were created with Unity’s Animation tools. Eye tracking was implemented with the Tobii XR SDK.

The virtual environment reproduces the scanning facility in Geneva (group 3). The MRI-specific environment, including the corridor, control room, scanner room, and MRI scanner, was manually created from scratch in Blender. The virtual environment matches the dimensions, lighting and colors of the real facility, and the virtual scanner is based on the MRI scanner used at the BBL. Finally, the scanner sounds were recorded from the real BBL scanner. The VR training session lasts about 20 minutes. During the session, an experimenter supervises the child and controls specific stages, including activation of the see-through mode, which allows the child to see the real surrounding environment through the headset cameras while being guided into the required lying position, and calibration of the eye-tracking system.

#### 2.3.3 Game sequence

The game is guided by a main companion, a friendly cat character named Chamallow, and populated by other animal characters. These characters make the environment less intimidating, reassure the child throughout, and reinforce the feeling that they are not facing the experience alone. The game consists of four successive steps (Figure 1):

1. *Tutorial*. The child starts in the BBL corridor, decorated with clouds, trees, and rainbows to make it child-friendly. A short tutorial introduces the controller functions through animated visual prompts, teaching the child how to turn, teleport and interact with objects and characters using the controllers.
2. *Familiarization and safety*. In the control room, the child learns that metal objects are not allowed in the scanner room. Animal characters arrive one by one carrying different objects, and the child decides whether each object is MRI-safe or must be left outside before entering the scanner room. The main companion then asks the child to find his son in the scanner room, which leads the child to explore the room and look closely at the scanner. The child then helps the companion’s son through a virtual scan: placing the head coil and mirror, sending the table into the bore, viewing the brain image on the control-room screen, and bringing him out again. Seeing another character go through the scan safely serves as a model for the child’s own examination.
3. *Exposure to the scan*. The main companion then tells the child that it is their turn. The experimenter switches on the headset’s see-through mode so that the child can lie down safely on a real bed, then switches back to VR. The child then goes through each step of a real examination in the first person: the head coil is placed, the mirror is positioned, the table rises and moves into the bore, and the companion leaves the room. The companion’s voice accompanies each step to reassure the child.
4. *Stillness training*. Inside the virtual scanner, the child sees a screen, through the mirror, with a cross and must fill a progress bar by fixing on the cross while keeping their head still. The cross is first static, then moves across the screen in increasingly complex patterns and at increasing speed across three levels. If head motion is detected, the progress bar stops filling, the screen borders flash red, the companion reminds them to keep still. Before each level, the child looks at an eye displayed in the center of the screen so that the experimenter can check the eye-tracking calibration. The companion praises the child after each level, and the game ends once all levels are completed.

**Figure 1.**
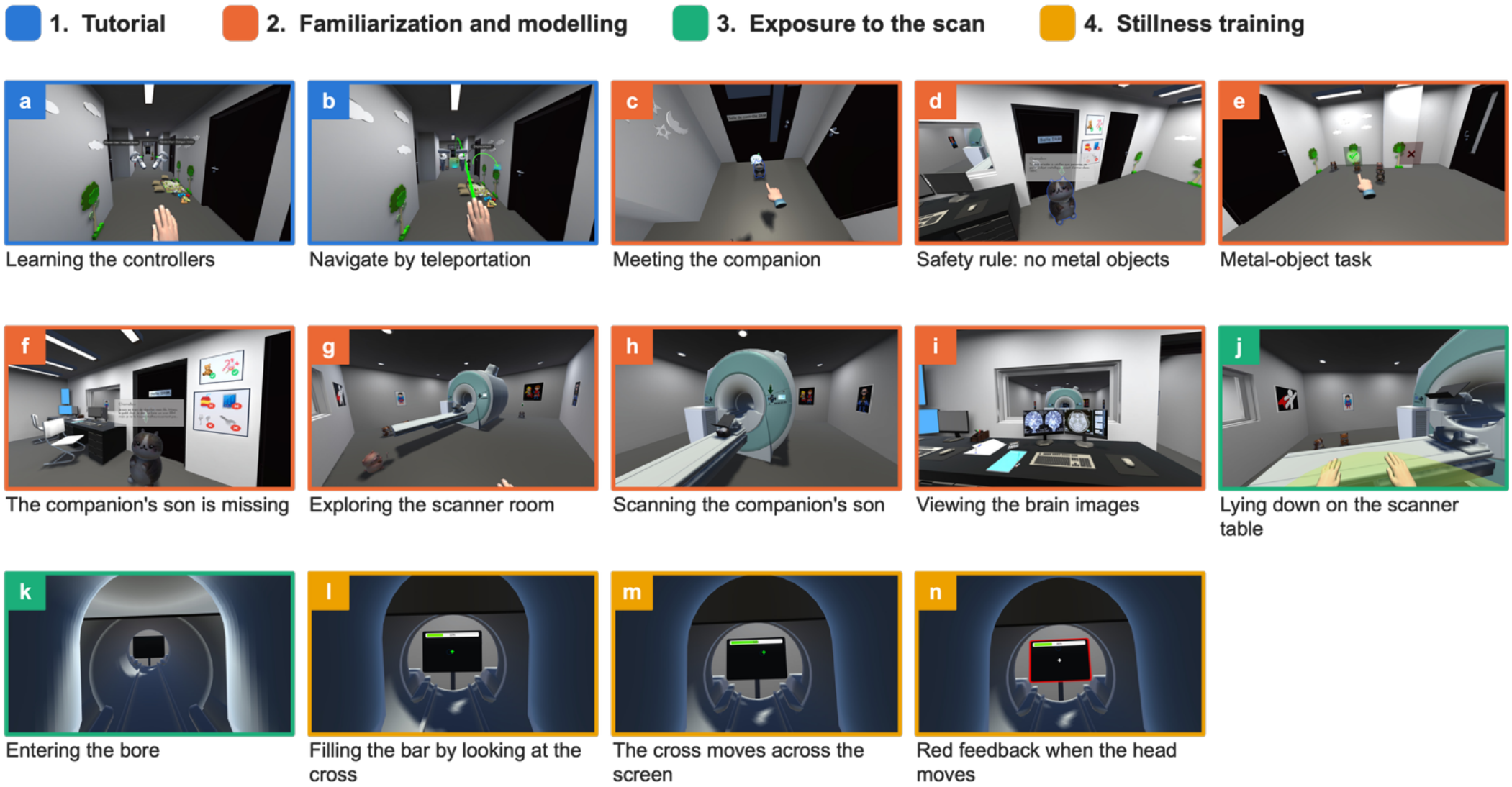
The four steps of PANDAWAN Adventure. Screenshots from the child’s point of view in the **virtual environment**. (1) Tutorial: the child learns to use the controllers (a) and to **navigate** by teleportation (b) in a child-friendly replica of the BBL laboratory corridor. (2) Familiarization and safety: the child meets the companion character (c), who explains that no metal object may enter the scanner room (d). The child then decides which characters can enter, depending on the objects they carry (e). The companion asks the child to find his son (f), which leads the child to explore the scanner room (g), place the son in the scanner (h) and view his brain images in the control room (i). (3) Exposure to the scan: the child lies down on a real bed using the headset’s see-through mode and experiences the steps of their own examination in VR (j), including entering the bore (k). (4) Stillness training: inside the virtual scanner, the child fills a progress bar by fixing on a cross while keeping the head still (l); eye movements are recorded by the headset’s built-in eye tracker. Across levels, the cross moves faster on the screen (m). When the child moves the head, the screen border turns red and the progress bar stops filling (n).

### 2.4 MRI data acquisition

After completing their preparation protocol, children were scanned on a 3T Siemens Magnetom Prisma Fit scanner equipped with a 64-channel head coil (either at the Lausanne University Hospital or at the BBL, University of Geneva). Resting-state fMRI data were acquired using a single-shot gradient-echo echo-planar imaging sequence. Resting-state fMRI data were acquired using a single-shot gradient-echo echo-planar imaging sequence. For groups 1 and 2, 720 volumes were acquired (TR = 500 ms, TE = 33 ms, flip angle = 47°, 48 axial slices, multiband factor = 8, voxel size = 2.4 × 2.4 × 2.6 mm). For group 3, 510 volumes were acquired (TR = 1000 ms, TE = 30 ms, flip angle = 58°, 51 axial slices, multiband factor = 3, in-plane GRAPPA factor = 2, voxel size = 2.5 mm isotropic). During the resting-state run, children were instructed to keep their eyes open and relax.

### 2.5 Head motion measures

As discussed in the Introduction, in-scanner head motion was used as a behavioral index of scan tolerance and was quantified with Framewise Displacement (FD; Power et al. 2012). FD indexes head movement from one volume to the next. It is calculated as the sum of the absolute values of the backward differences of the six realignment parameters (the three translations *dx*, *dy*, *dz*; and the three rotations *α*, *β*, *γ*):

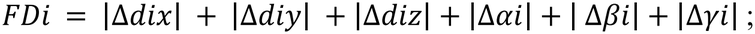

where *Δdᵢₓ = d₍ᵢ₋₁₎ₓ − dᵢₓ*, and similarly for the other parameters.

Rotations were converted from radians to millimeters as displacement on the surface of a sphere with a radius of 50 mm, which approximates the distance from the center of the head to the cortex (Power et al. 2012). Resting-state fMRI data were preprocessed using the fMRIPrep (v24.1.1) default pipeline (Esteban et al. 2019), which computes FD for each volume as described above. For each participant, we extracted mean FD and maximum FD across the resting-state run as primary measures of head motion.

### 2.6 Statistical analysis

Statistical analyses were conducted in R (version 4.3.3). Descriptive statistics are reported in Table 1. Because mean FD and maximum FD were strongly right-skewed, both were log-transformed before analysis. Age was mean-centered. To test group differences in head motion while accounting for age, we ran two analyses of covariance (ANCOVAs), one for mean FD and one for maximum FD. Preparation group was a fixed factor, and age and sex were covariates. Type III sums of squares were used. The homogeneity of regression slopes was also checked by testing the group x age interaction. Because variances differed between groups, we confirmed the group effect using heteroscedasticity-consistent standard errors (HC3). Adjusted means were backtransformed to the original scale and are reported as geometric means in millimeters. Post-hoc pairwise comparisons were Bonferroni-corrected and are reported as ratios of geometric means. Effect sizes are reported as partial eta squared (η^2^_p_). Finally, because the groups differed in age range, the ANCOVAs were repeated in children aged 6 to 9 years, the age range common to all three groups.

## 3. Results

Group characteristics are shown in Table 1. After controlling for age and sex, preparation group had a significant effect on mean FD (F(2, 258) = 28.63, p < .001, η^2^_p_ = .18) (Figure 2A). The adjusted geometric mean FD was 0.37 mm [95% CI: 0.30–0.44] in the explanations group, 0.28 mm [0.23–0.34] in the mock-scanner group and 0.15 mm [0.13–0.17] in the PANDAWAN Adventure group. Children who additionally completed the PANDAWAN Adventure moved less than children who received explanations only (ratio = 2.42 [1.81–3.22], p < .001) and children who received explanations and mock-scanner training (ratio = 1.86 [1.37–2.54], p < .001). The groups 1 and 2 did not differ (ratio = 1.30 [0.95–1.77], p = .13). Mean FD decreased with age (F(1, 258) = 29.27, p < .001, η^2^_p_ = .10) but did not differ by sex (p = .51).

**Figure 2.**
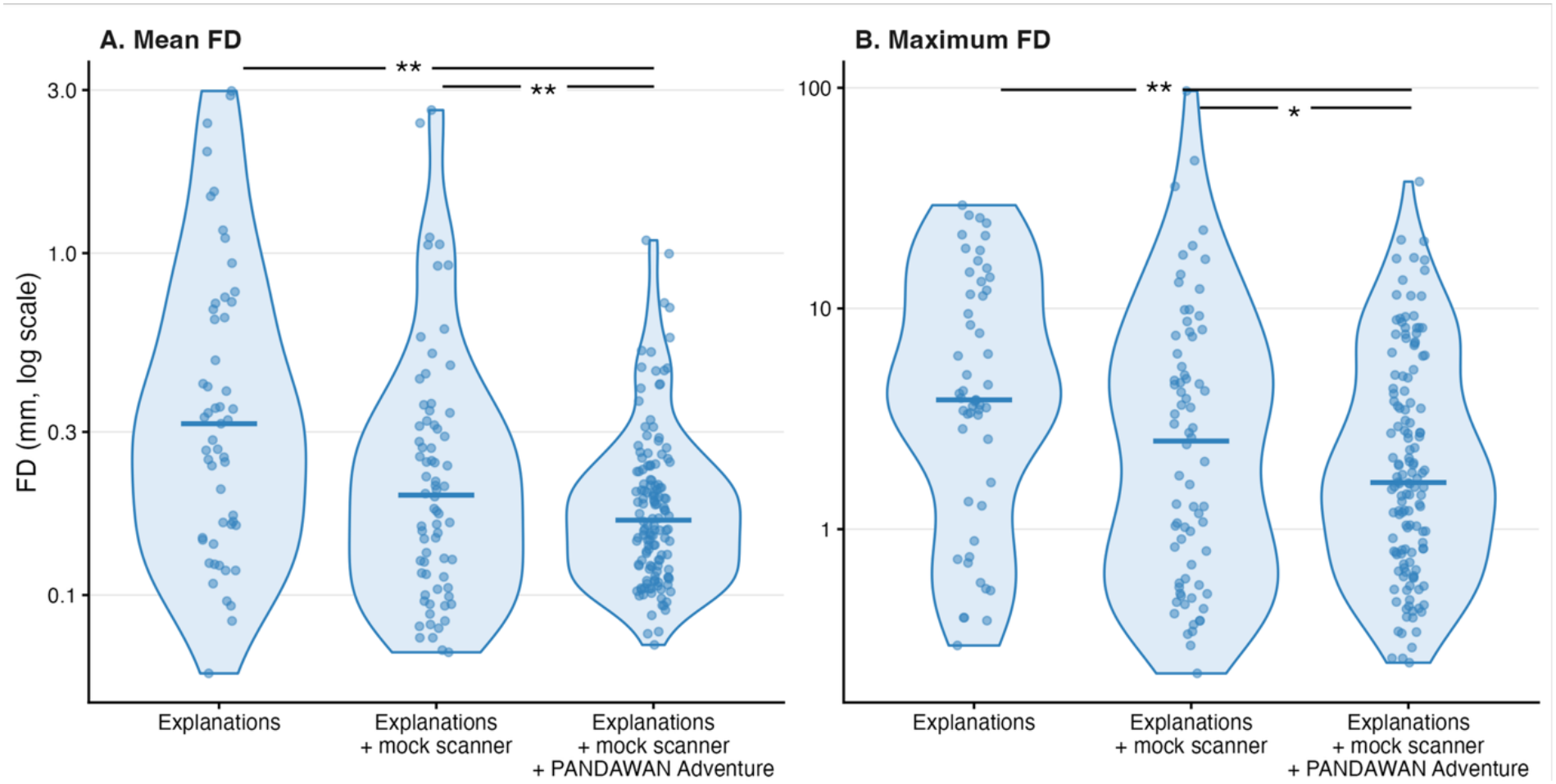
In-scanner head motion by preparation group. **(A)** Mean and **(B)** maximum framewise displacement (FD) during a resting-state fMRI run, for children who received oral explanations only (group 1, n = 53), explanations and a mock-scanner session (group 2, n = 72), or explanations, a mock-scanner session and PANDAWAN Adventure (group 3, n = 138). Violin plots show the distribution of values, dots show individual children, and horizontal grey bars show group medians. The y-axes use a logarithmic scale.

Maximum FD showed the same pattern (F(2, 258) = 13.65, p < .001, η^2^_p_ = .1) (Figure 2B). Adjusted geometric means were 4.44 mm [[95% CI: 3.18–6.19] in group 1, 3.33 mm [2.39– 4.65] in the group 2, and 1.51 mm [1.20–1.90] in the PANDAWAN Adventure group (group 3). The PANDAWAN Adventure group had a lower maximum FD than the group 1 (ratio = 2.94 [1.76–4.91], p < .001) and the group 2 (ratio = 2.21 [1.28–3.83], p = .002). The groups 1 and 2 did not differ (ratio = 1.33 [0.77–2.31], p = .64).

For both measures, the group × age interaction was not significant (mean FD: p = .48; maximum FD: p = .97). The group effects remained significant with heteroscedasticity-consistent standard errors (mean FD: F(2, 258) = 21.31; maximum FD: F(2, 258) = 13.79; both p < .001).

Finally, restricting the analysis to children aged 6–9 years gave similar results for mean FD (n = 23, 20 and 136, respectively for each group) gave similar results for mean FD (F(2, 174) = 20.07, p < .001, η^2^_p_ = .19). The PANDAWAN Adventure group moved less than both the group 1 (p < .001) and the group 2 (p = .005). For maximum FD, the group effect remained significant (F(2, 174) = 8.12, p < .001, η^2^_p_ = .09). The PANDAWAN Adventure group differed from the group 1 (p = .001), but not from the group 2 (p = .065).

## 4. Discussion

This study examined whether adding PANDAWAN Adventure, a VR serious game, to oral explanations and a mock-scanner training reduce in-scanner head motion in children. After controlling for age and sex, children who completed PANDAWAN Adventure showed the lowest head motion of the three groups with a large effect size. Their typical mean FD was less than half that of children who received explanations only (ratio = 2.4) and about half that of children who also had mock-scanner training (ratio = 1.9). Maximum FD showed a similar pattern.

The benefit observed in the VR group was additional to mock-scanner training, as all children in this group had previously completed a mock-scanner session. This extends previous work showing that mock-scanner training reduces head motion (Carter et al. 2010; Gao et al. 2023; Horien et al. 2020): VR preparation may provide a further benefit even after such training. Several features of PANDAWAN Adventure may explain this. First, the child goes through each stressful stage of the exam one by one: entering the room, lying down, having the coil placed on their head, entering the tunnel, and finding themselves alone. Throughout this comprehensive familiarization process, a reassuring character accompanies them. In line with emotional processing theory (Foa & Kozak, 1986), this gradual confrontation with the feared situation in a safe and playful setting can help children to form new, non-threatening associations with the scanner, which then counteract their initial fear (Craske et al., 2014). Second, before undergoing the exam themselves, the children helped another character go through an MRI exam. This is a form of “learning by doing”. Finally, PANDAWAN Adventure includes explicit stillness training with immediate feedback. This feature is absent from oral explanations and was only implicit in mock-scanner sessions, although some mock-scanner protocols include motion real-time feedback (Gao et al. 2023; Greene et al. 2018). Combined with such feedback, mock-scanner training can be highly effective, particularly in younger children (Greene et al. 2018). VR, however, offers a lower-cost and more portable way to deliver this kind of training (Nakarada-Kordic et al. 2020).

Our findings can be compared with those of other teams developing VR preparation for paediatric MRI. Most have assessed anxiety, with mixed outcomes. A recent randomized trial found no effect of a VR game on procedural anxiety, fear or physiological stress (Gardner et al. 2026), and a meta-analysis found no significant reduction in pre-MRI anxiety (Saliba et al. 2025). In contrast, the few recent studies preprint that measured head motion found results consistent with ours (Yang et al. 2025; Roberts et al. 2025). Our study extends these findings to head motion measured during a real MRI examination, in a larger sample of younger children. This suggests that VR preparation may improve children’s behaviour in the scanner even when self-reported anxiety does not change, possibly because anxiety questionnaires are not sensitive to the specific fear associated with the MRI machine that causes the movements (Dantendorfer et al. 1997).

Children who received mock-scanner training did not differ significantly from those who received explanations only. This was unexpected, given the evidence that mock scanners are effective (Carter et al. 2010; Gao et al. 2023; Thestrup et al. 2023). However, the observed trend was in the expected direction, with lower motion after mock-scanner training. This may be explained by the lack of motion feedback during the mock-scanner session of our study, which may be the key factor that makes mock-scanner training particularly effective.

Head movements are a behavioral indicator of a child’s tolerance of the scan and have been linked to MRI-related anxiety in children (Eijlers et al., 2023). While findings in adults are mixed (Dantendorfer et al., 1997; Klaming et al., 2015), our results are therefore consistent with the hypothesis that VR preparation reduces procedural distress. An alternative hypothesis, not mutually exclusive with the previous one, is that the reduction in movements might reflect an acquired skill rather than a reduction in anxiety: children who practiced keeping their head still may simply have done so better during the scan. This stillness training may thus also address the natural tendency of children to move due to immature inhibitory control, sustained attention, and motor self-regulation (Engelhardt et al. 2017). A similar dissociation was reported by Törnqvist et al. (2006), who found that detailed written information reduced motion artefacts without reducing anxiety. Successfully mastering a stillness task may, in itself, boost children’s confidence in their ability to cope with the examination (Bandura 1977). Regardless of the underlying mechanism, a reduction in movement is a meaningful outcome. It increases the proportion of usable images and reduces the need for repeat scans or sedation. This is relevant beyond clinical practice: in developmental neuroscience and psychology research, where sedation is generally not an option and a large proportion of children fail at least one fMRI run (Yerys et al. 2009), a portable preparation tool could reduce data loss and the associated costs.

This study has several limitations. First, the three groups came from independent studies conducted at two sites, by different teams and for different purposes, and were combined retrospectively. The groups may therefore differ in characteristics other than preparation. The VR group was also larger, younger and more homogeneous in age. We controlled for age and confirmed the main results in the common age range, but residual confounding cannot be ruled out. Additionally, the groups were scanned with different resting-state protocols, which affects FD in opposite directions. The shorter TR in groups 1 and 2 reduces frame-to-frame displacement for the same movement, which works against our hypothesis. However, fast multiband sequences are sensitive to respiration-related ‘pseudomotion’, which inflates FD (Power et al. 2019). The net effect cannot be determined from the present data, so the size of the group differences should be interpreted with caution.

To confirm our results, a single-center randomized trial following an identical data collection protocol is now needed. It should include validated measures of children’s anxiety to test whether VR preparation reduces anxiety and whether this mediates the decrease in head motion. Future work should also identify which components of PANDAWAN Adventure drive the effect, and whether children with elevated anxiety benefit most. The addition of PANDAWAN Adventure game to verbal explanations and mock-scanner training was associated with markedly lower head motion in children. Pending confirmation by a randomized study, virtual reality serious games appear to be a promising, low-cost, and non-pharmacological way to help children cope better with MRI scans and improve image quality, in both clinical and research settings.

## Data Availability

All data produced in the present study are available upon reasonable request to the authors.

## Acknowledgements

This study was conducted using the virtual reality and imaging platforms of the Brain and Behaviour Laboratory (BBL) supported by the Swiss Center for Affective Sciences (CISA) and by the Cognitive and Affective Neuroimaging Section of Center for Biomedical Imaging (CIBM). Funding: This work was supported by the Private Foundation of the Geneva University Hospitals (Fondation Privée des HUG) through the Innovation Day Poster Prize. The dataset of group 1 and group 2 was supported by the National Center of Competence in Research in (NCCR) Affective sciences; by the Swiss National Science Foundation (n°51NF40-104897). The dataset of group 3 was supported by the Swiss National Science Foundation (SNSF 214977). Imaging was supported by the BBL, the CIBM, the Université de Lausanne (UNIL), Université de Genève (UNIGE), Hôpitaux Universitaires de Genève (HUG), Centre Hospitalier Universitaire Vaudois (CHUV), Ecole Polytechnique Fédérale de Lausanne (EPFL), and the Leenaards and Jeantet Foundations.

## REFERENCES

Afacan, Onur, Burak Erem, Diona P. Roby, et al. 2016. “Evaluation of Motion and Its Effect on Brain Magnetic Resonance Image Quality in Children.” Pediatric Radiology 46 (12): 1728–35. 10.1007/s00247-016-3677-9.

Ahmed, Mohammad I., Maureen A. Farrell, Katie Parrish, and Aman Karla. 2011. “Preoperative Anxiety in Children Risk Factors and Non-Pharmacological Management.” Middle East Journal of Anaesthesiology 21 (2): 153–64.

Artunduaga, Maddy, C. Amber Liu, Cara E. Morin, et al. 2021. “Safety Challenges Related to the Use of Sedation and General Anesthesia in Pediatric Patients Undergoing Magnetic Resonance Imaging Examinations.” Pediatric Radiology 51 (5): 724–35. 10.1007/s00247-021-05044-5.

Ashmore, Jonathan, Jerome Di Pietro, Kelly Williams, et al. 2019. “A Free Virtual Reality Experience to Prepare Pediatric Patients for Magnetic Resonance Imaging: Cross-Sectional Questionnaire Study.” JMIR Pediatrics and Parenting 2 (1): e11684. 10.2196/11684.

Bandura, Albert. 1977. “Self-Efficacy: Toward a Unifying Theory of Behavioral Change.” Psychological Review 84 (2): 191–215. 10.1037/0033-295X.84.2.191.

Barnea-Goraly, Naama, Stuart A. Weinzimer, Katrina J. Ruedy, et al. 2014. “High Success Rates of Sedation-Free Brain MRI Scanning in Young Children Using Simple Subject Preparation Protocols with and without a Commercial Mock Scanner–the Diabetes Research in Children Network (DirecNet) Experience.” Pediatric Radiology 44 (2): 181–86. 10.1007/s00247-013-2798-7.

Bray, Lucy, Lisa Booth, Victoria Gray, Michelle Maden, Jill Thompson, and Holly Saron. 2022. “Interventions and Methods to Prepare, Educate or Familiarise Children and Young People for Radiological Procedures: A Scoping Review.” Insights into Imaging 13 (1): 146. 10.1186/s13244-022-01278-5.

Carl, Emily, Aliza T. Stein, Andrew Levihn-Coon, et al. 2019. “Virtual Reality Exposure Therapy for Anxiety and Related Disorders: A Meta-Analysis of Randomized Controlled Trials.” Journal of Anxiety Disorders 61 (January): 27–36. 10.1016/j.janxdis.2018.08.003.

Carter, Amanda J., Mary-Louise C. Greer, Simon E. Gray, and Robert S. Ware. 2010. “Mock MRI: Reducing the Need for Anaesthesia in Children.” Pediatric Radiology 40 (8): 1368–74. 10.1007/s00247-010-1554-5.

Craske, Michelle G., Michael Treanor, Christopher C. Conway, Tomislav Zbozinek, and Bram Vervliet. 2014. “Maximizing Exposure Therapy: An Inhibitory Learning Approach.” Behaviour Research and Therapy 58 (July): 10–23. 10.1016/j.brat.2014.04.006.

Dantendorfer, Karl, Michaela Amering, Alexander Bankier, et al. 1997. “A Study of the Effects of Patient Anxiety, Perceptions and Equipment on Motion Artifacts in Magnetic Resonance Imaging.” Magnetic Resonance Imaging 15 (3): 301–6. 10.1016/S0730-725X(96)00385-2.

Eijlers, Robin, Elisabet Blok, Tonya White, et al. 2023. Internalizing and Externalizing Behaviors in School-Aged Children Are Related to State Anxiety during Magnetic Resonance Imaging. 3 (July): 10. 10.52294/001c.85071.

Eijlers, Robin, Elisabeth M. W. J. Utens, Lonneke M. Staals, et al. 2019. “Systematic Review and Meta-Analysis of Virtual Reality in Pediatrics: Effects on Pain and Anxiety.” Anesthesia & Analgesia 129 (5): 1344–53. 10.1213/ANE.0000000000004165.

Engelhardt, Laura E., Mary Abbe Roe, Jenifer Juranek, et al. 2017. “Children’s Head Motion during fMRI Tasks Is Heritable and Stable over Time.” Developmental Cognitive Neuroscience 25 (June): 58–68. 10.1016/j.dcn.2017.01.011.

Erdős, Sándor, Flóra Papik, Nyáry Dorottya, et al. 2025. “Comparing Virtual Reality-Based Simulation, Booklet-Based and Standard Preparation Methods for Pediatric Magnetic Resonance Imaging (MR-VR): Study Protocol for a Randomized Clinical Trial.” Virtual Reality 29 (3): 95. 10.1007/s10055-025-01176-3.

Esteban, Oscar, Christopher J. Markiewicz, Ross W. Blair, et al. 2019. “fMRIPrep: A Robust Preprocessing Pipeline for Functional MRI.” Nature Methods 16 (1): 1. 10.1038/s41592-018-0235-4.

Foa, Edna B., and Michael J. Kozak. 1986. “Emotional Processing of Fear: Exposure to Corrective Information.” Psychological Bulletin 99 (1): 20–35. 10.1037/0033-2909.99.1.20.

Gao, Peng, Yin-Shan Wang, Qiu-Yu Lu, et al. 2023. “Brief Mock-Scan Training Reduces Head Motion during Real Scanning for Children: A Growth Curve Study.” Developmental Cognitive Neuroscience 61 (June): 101244. 10.1016/j.dcn.2023.101244.

Gardner, Julien, Christine Genest, Jean Théroux, et al. 2026. “Virtual Reality Game Preparation for Management of Anxiety in Children Scheduled for a Magnetic Resonance Imaging (IMAGINE): A Randomized Controlled Trial.” Journal of Medical Extended Reality 3 (January): 29941520261466414. 10.1177/29941520261466414.

Greene, Deanna J., Jonathan M. Koller, Jacqueline M. Hampton, et al. 2018. “Behavioral Interventions for Reducing Head Motion during MRI Scans in Children.” NeuroImage 171 (May): 234–45. 10.1016/j.neuroimage.2018.01.023.

Horien, Corey, Scuddy Fontenelle, Kohrissa Joseph, et al. 2020. “Low-Motion fMRI Data Can Be Obtained in Pediatric Participants Undergoing a 60-Minute Scan Protocol.” Scientific Reports 10 (1): 21855. 10.1038/s41598-020-78885-z.

Kain, Zeev N., Linda C. Mayes, Theresa Z. O’Connor, and Domenic V. Cicchetti. 1996. “Preoperative Anxiety in Children Predictors and Outcomes.” Archives of Pediatrics & Adolescent Medicine 151 (6): 636. 10.1001/archpedi.1996.02170370016002.

Klaming, Laura, Daisy Van Minde, Hans Weda, Tim Nielsen, and Lucien E. M. Duijm. 2015. “The Relation Between Anticipatory Anxiety and Movement During an MR Examination.” Academic Radiology 22 (12): 1571–78. 10.1016/j.acra.2015.08.020.

Mitgutsch, Konstantin, and Narda Alvarado. 2012. “Purposeful by Design?: A Serious Game Design Assessment Framework.” Proceedings of the International Conference on the Foundations of Digital Games, May 29, 121–28. 10.1145/2282338.2282364.

Nakarada-Kordic, I., S. Reay, G. Bennett, J. Kruse, A. M. Lydon, and J. Sim. 2020. “Can Virtual Reality Simulation Prepare Patients for an MRI Experience?” Radiography 26 (3): 205–13. 10.1016/j.radi.2019.11.004.

Power, Jonathan D., Kelly A. Barnes, Abraham Z. Snyder, Bradley L. Schlaggar, and Steven E. Petersen. 2012. “Spurious but Systematic Correlations in Functional Connectivity MRI Networks Arise from Subject Motion.” NeuroImage 59 (3): 2142–54. 10.1016/j.neuroimage.2011.10.018.

Power, Jonathan D., Charles J. Lynch, Benjamin M. Silver, Marc J. Dubin, Alex Martin, and Rebecca M. Jones. 2019. “Distinctions among Real and Apparent Respiratory Motions in Human fMRI Data.” NeuroImage 201 (November): 116041. 10.1016/j.neuroimage.2019.116041.

Powers, Mark B., and Paul M. G. Emmelkamp. 2008. “Virtual Reality Exposure Therapy for Anxiety Disorders: A Meta-Analysis.” Journal of Anxiety Disorders 22 (3): 561–69. 10.1016/j.janxdis.2007.04.006.

Roberts, David M., Jingwei Chen, Laura K. Martinez, Thomas J. Green, and Rachel A. Wilson. 2025. “VR-Based Anxiety Reduction Framework for Pediatric MRI Using Gamified Biofeedback.” Preprint, In Review, September 30. 10.21203/rs.3.rs-7737172/v1.

Saliba, Thomas, Yasser Aleman-Gomez, and David Rotzinger. 2025. “VR Training for Pediatric MRI for Exam Anxiety: A Meta-Analysis.” Journal of Medical Imaging and Radiation Sciences 56 (6): 102113. 10.1016/j.jmir.2025.102113.

Stunden, Chelsea, Kirsten Stratton, Sima Zakani, and John Jacob. 2021. “Comparing a Virtual Reality–Based Simulation App (VR-MRI) With a Standard Preparatory Manual and Child Life Program for Improving Success and Reducing Anxiety During Pediatric Medical Imaging: Randomized Clinical Trial.” Journal of Medical Internet Research 23 (9): e22942. 10.2196/22942.

Suzuki, Akane, Rio Yamaguchi, Leesa Kim, Takuya Kawahara, and Ayaka Ishii-Takahashi. 2023. “Effectiveness of Mock Scanners and Preparation Programs for Successful Magnetic Resonance Imaging: A Systematic Review and Meta-Analysis.” Pediatric Radiology 53 (1): 142–58. 10.1007/s00247-022-05394-8.

Thestrup, Jakob, Jane Hybschmann, Thurid W. Madsen, et al. 2023. “Nonpharmacological Interventions to Reduce Sedation and General Anesthesia in Pediatric MRI: A Meta-Analysis.” Hospital Pediatrics 13 (10): e301–13. 10.1542/hpeds.2023-007289.

Törnqvist, E., Å. Månsson, E. M. Larsson, and I. Hallström. 2006. “Impact of Extended Written Information on Patient Anxiety and Image Motion Artifacts during Magnetic Resonance Imaging.” Acta Radiologica 47 (5): 474–80. 10.1080/02841850600690355.

Yang, Yue, Mengyao Guo, Yuxuan Wu, et al. 2025. “VR MRI Training for Adolescents: A Comparative Study of Gamified VR, Passive VR, 360° Video, and Traditional Educational Video.” Version 2. Preprint, arXiv. 10.48550/ARXIV.2504.09955.

Yerys, Benjamin E., Kathryn F. Jankowski, Devon Shook, et al. 2009. “The fMRI Success Rate of Children and Adolescents: Typical Development, Epilepsy, Attention Deficit/Hyperactivity Disorder, and Autism Spectrum Disorders.” Human Brain Mapping 30 (10): 3426–35. 10.1002/hbm.20767.

